# Immunization coverage among Indigenous children in Chile: a record linkage approach

**DOI:** 10.64898/2026.12.02.26369546

**Authors:** Cristian Flores Peñailillo, María Jesús Maass Olea, María Paz Bertoglia Arredondo, Felipe A. Medina Marín, Andrea Álvarez Carimoney, Sandra A. Flores Alvarado

**Author notes:** Correspondence: Sandra A. Flores Alvarado, Escuela de Salud Pública, Universidad de Chile, Av. Independencia #939, Independencia Chile.

## Abstract

**Introduction:** Ethnicity-disaggregated data are essential for reducing gaps in health outcomes, like vaccination. In Chilean health registries, indigenous status shows low completeness and consistency, so the focalization of public policy can’t be evaluated. We compared vaccination coverage and timeliness between Indigenous and non-Indigenous children by reconstructing indigenous status in the National Immunization Registry (NIR).

**Methods:** We carried out a population-based retrospective study of a cohort of 994,278 live births (2018-2022). We reconstructed Indigenous status by linking NIR and birth records to administrative registries. Indigenous status was consolidated through a deterministic union, including maternal descent-based criteria. We determined first-dose coverage of bacille Calmette–Guérin (BCG), hexavalent, and measles, mumps, and rubella (MMR) vaccines by Indigenous status, birth cohort, and macrozone, and analyzed timeliness of six schedule milestones (2019-2022 cohorts) using a WLW marginal Cox model.

**Results:** Deterministic linkage increased Indigenous status identification from 1.77% in the NIR to 14.34% in the consolidated record. Coverage was similar or higher among Indigenous children for all vaccines and years. Hexavalent vaccine coverage exceeded 94% in both groups; BCG reached 95% in Indigenous and 90% in non-Indigenous children; MMR coverage declined between 2018 and 2021: 95.3% to 85.5% in Indigenous and 94.4% to 83.5% in non-Indigenous. Indigenous children completed the milestone slightly earlier; this advantage narrowed in 2020 and widened in 2022. Far North macrozone showed the latest milestone completion (HR 0.797), the largest BCG gap (7.6% average difference), and the lowest 2021 MMR coverage, 80.5% and 78.0% for Indigenous and non-Indigenous children, respectively.

**Conclusion:** Deterministic linkage recovered Indigenous status. Indigenous children were advantaged in coverage and timeliness for the vaccines studied, against expectations from international evidence. MMR decline and territorial gaps call for disaggregated equity monitoring and better recording of Indigenous status in health records.

## Introduction

The systematic recording and analysis of disaggregated health information is an essential input for conducting effective public health actions and assessing equitable access to health services, particularly in populations facing processes of historical vulnerabilization, such as Indigenous peoples (1). International evidence consistently documents worse health outcomes in Indigenous than in non-Indigenous populations, with persistent inequalities in infectious diseases, malnutrition, and chronic diseases, stemming from structural inequities and historical marginalization (2,3). In maternal and newborn health, consistent gaps have also been described in the coverage of prenatal, delivery, and postnatal care for Indigenous women compared with the rest of the population in several countries in the Region of the Americas (4). Detecting and reducing these gaps requires reliable, ethnicity-disaggregated data, which is a priority for regional health policy, since without this information, the capacity to formulate and target effective policies and interventions according to the needs of each population is limited (5). In response, Chile has formulated policies and programs to improve the equity and cultural relevance of health care for Indigenous peoples. These include the Special Program of Health and Indigenous Peoples (PESPI) (6) and the Health and Indigenous Peoples Policy, which are part of the institutional response to the health needs of Indigenous peoples. This framework is complemented by technical standards to standardize the registry of Indigenous status in health information systems, a necessary condition for identifying gaps and guiding health actions (7).

Immunization is one of the most cost-effective health interventions, surpassed only by safe drinking water (8), since access to it—or lack thereof—can determine morbidity and mortality from vaccine-preventable diseases. In Latin America and the Caribbean, childhood vaccination coverage has recovered to pre-pandemic levels, with coverage of the third dose of DTP vaccine (which protects against diphtheria, tetanus, and pertussis) reaching 83% in 2025, compared with 92% in Chile (9); however, coverage gaps persist and continue to cause outbreaks of vaccine-preventable diseases such as measles (10). The number of unvaccinated children under one year of age in the Region of the Americas fell from 1.3 (2024) to 1.1 million (2025), according to the latest WHO and UNICEF estimates (11-13). The experience of the COVID-19 pandemic reinforced this pattern by revealing difficulties in sustaining timely and equitable coverage, even in priority groups; in some contexts, lower coverage was observed among Indigenous populations than in the general population (14). An extreme case of this lack of protection is that of *zero-dose* children, that is, those who have not received any dose of routine vaccines and therefore bear the greatest risk of illness and death from preventable causes. International evidence shows that ethnicity is a relevant determinant of this condition, as children belonging to majority ethnic groups tend to have a lower prevalence of zero-dose status than the rest of the population, placing minorities and Indigenous peoples among the groups most likely to be left entirely outside vaccination (15). In this context, the Immunization Agenda 2030, the WHO global strategy for the 2021–2030 decade, places equity among its strategic priorities under the motto "leave no one behind," and proposes identifying and reaching under-vaccinated and disadvantaged populations, as well as expanding disaggregated data systems to map and monitor these groups (16).

In Chile, preventive services related to immunization are organized through the National Immunization Program (NIP), created in 1978, which defines vaccination schedules by age, territory, target groups, and epidemiological situation, guaranteeing free and mandatory access to programmatic vaccines for all residents of the country who belong to the target groups (17-18). The mandatory nature of these vaccines is grounded in the Health Code (19) and is established through decrees subsequently updated by the health authority. This regulatory framework seeks to ensure access to vaccination for the target population; therefore, belonging to an Indigenous people should not constitute a barrier to receiving the pertaining vaccines scheduled for childhood. These services are monitored through the

National Immunization Registry (NIR), a nominal electronic information system that allows the vaccines and immunizations administered to each person to be identified and tracked, together with their dates of administration and type of strategy (campaign vaccines, routine programmatic strategies (20), newborn immunization, and international vaccination centers) throughout the life course (21,22). This information is a fundamental input for evaluating two complementary dimensions of program performance: vaccination coverage and timeliness. Coverage expresses the proportion of the target population that has received a given vaccine, passive immunization, or dose, whereas timeliness establishes when it is administered relative to the age or life stage recommended in the programmatic schedule. Evaluating both dimensions is relevant, because high coverage may coexist with delays that prolong periods of susceptibility to vaccine-preventable diseases and mask differences between population groups (23,24).

Despite the universal nature of the NIP, vaccination coverage and timeliness could differ between Indigenous and non-Indigenous populations. The conditions of historical vulnerabilization affecting Indigenous peoples may translate into barriers to access and continuity of care, with possible consequences both for the receipt of vaccines and immunizations and for the timing of their administration. Therefore, assessing equity in immunization requires analyzing both dimensions disaggregated by Indigenous status and territory, without assuming that a common regulatory framework guarantees equivalent outcomes across populations. Despite regulatory and programmatic progress, implementing the recording of Indigenous status in health registries has been challenging, possibly due to the perception that Indigenous self-identification may lead to differential healthcare, given the historical discrimination and racism against this population (25). The variable shows low completeness and low consistency across sources—1.5-5% according to different health registries, vs 12,8% in the 2017 census (26)—, thereby limiting its use in decision-making, which in turn reduces its value for epidemiological diagnosis and the evaluation of health policies (25).

In this context, administrative record linkage offers an alternative for recovering information on Indigenous status by linking the NIR with other government data sources that record this variable. This strategy makes it possible to complement the Indigenous identification available in health records and to support the analysis of vaccination coverage and timeliness by population group. On this basis, the present study aims to compare the childhood immunization profile between the population belonging and not belonging to Indigenous peoples in Chile, considering programmatic immunization strategies between 2018 and 2022, through deterministic linkage of multiple state administrative registries. The comparison covers vaccination coverage and timeliness by Indigenous status, birth cohort, and region, together with an assessment of the quality of the variable’s recording across the information sources used.

## Methods

### Study design and data sources

An observational, retrospective, analytical study was conducted using the population-based databases of the NIR and of birth records for 2018–2022, provided by the Department of Health Statistics and Information. Data were accessed for research purposes on April 10th, 2025. To avoid reidentification, an anonymized identifier was used. Details of the information provided, the originating public agency, and the variables of interest in each database are shown in Table 1.

**Table 1.** Data sources and variables of interest.

| **Database** | **Public agency** | **Variables** |
|---|---|---|
| Birth records | Ministry of Health | ➔ Anonymized unique identifier (ID)<br>➔ Date of birth<br>➔ Sex<br>➔ Region of residence<br>➔ Newborn indigenous status<br>➔ Encrypted maternal unique identifier<br>➔ Maternal indigenous status |
| National Immunization Registry (NIR) | Ministry of Health | ➔ Anonymized unique identifier (ID)<br>➔ Date of birth<br>➔ Sex<br>➔ Region of residence<br>➔ Immunization<br>➔ Date of immunization<br>➔ Dose<br>➔ Eligibility criterion<br>➔ Indigenous status |
| National Indigenous Development Corporation (CONADI) | Ministry of Social Development and Family | ➔ Anonymized unique identifier (ID)<br>➔ Indigenous status |
| Social Household Registry (RSH) | Ministry of Social Development and Family | ➔ Anonymized unique identifier (ID)<br>➔ Indigenous status |

### Population and data management

In the NIR database (Figure 1 and Supplementary Material 1), the study considered the programmatic vaccines administered during the first year of life against tuberculosis (BCG vaccine, derived from bacille Calmette–Guérin; a single dose given in the maternity ward to newborns to prevent severe forms of tuberculosis), measles, mumps and rubella vaccine (MMR; trivalent vaccine against measles, mumps and rubella, administered in a two-dose schedule, the first at 12 months) and hexavalent vaccine (which protects against hepatitis B, diphtheria, tetanus, pertussis, invasive disease caused by H. influenzae type b, and poliomyelitis; 2019–2022 schedule: 2, 4, 6 and 18 months; 2018: 2 and 4 months) between 2018 and 2022 (N = 991,315). The immunization database was then linked to the birth records database (N = 994,301), verifying the match between the unique identifier and the date of birth (detailed data management in Supplementary Material 1); in this way, information on vaccination against the studied pathogens was obtained for all children born during the study period (N = 994,278). The database comprised five cohorts, each followed for 24 months, according to year of birth: 2018 cohort (N = 221,730), 2019 cohort (N = 210,185), 2020 cohort (N = 194,978), 2021 cohort (N = 177,254), and 2022 cohort (N = 190,131). For each vaccine, compliance with the programmatic vaccination criterion, the vaccine administered, and the dose administered (depending on each vaccine) were reviewed, identifying those vaccinated with at least one dose of the study vaccines (N = 983,910) (22,27). Indigenous status was then consolidated into a single variable.

**Figure 1.**
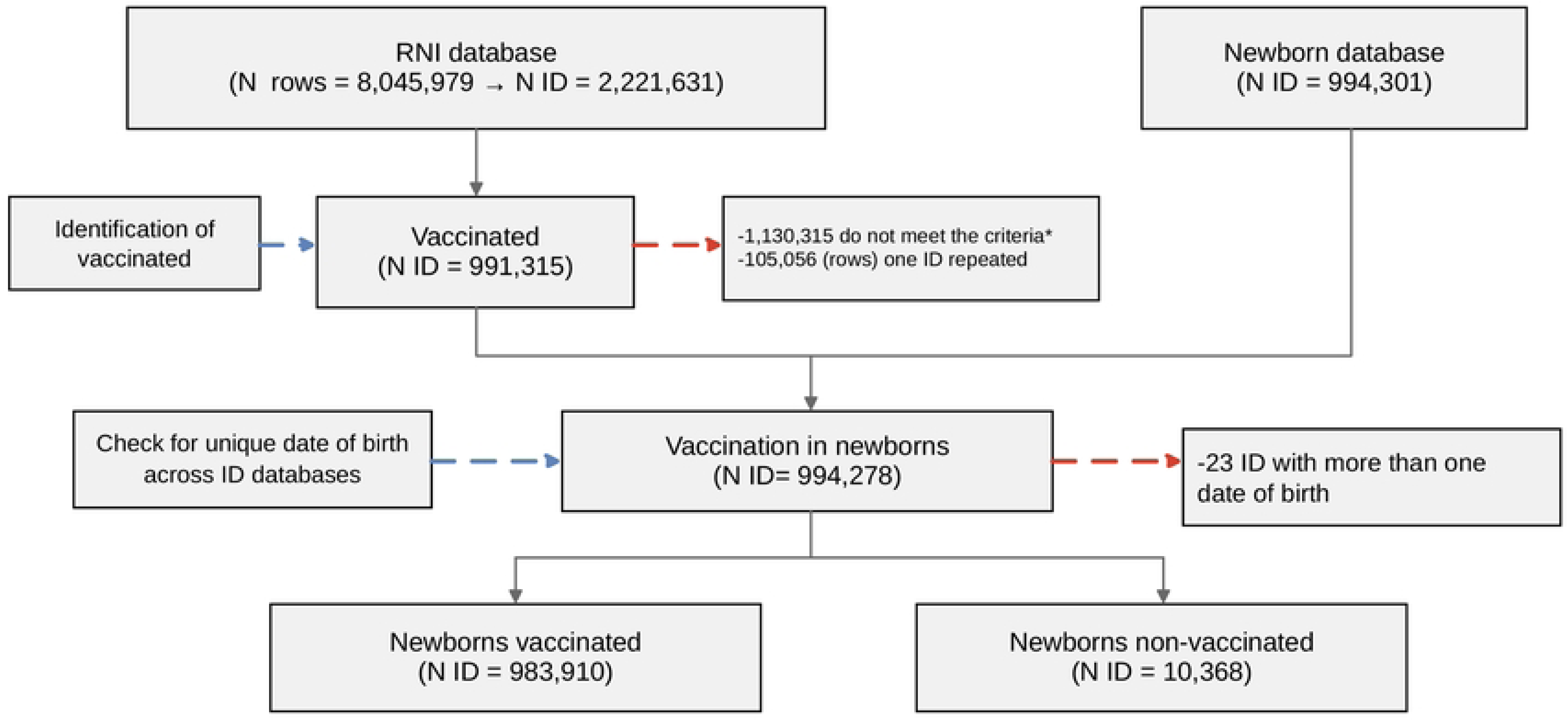
Flow diagram of database cleaning and linkage. Flow diagram of the study database management. “N ID” within the boxes means the number of unique IDs. Dashed blue arrows indicate the process to perform; red arrows indicate the exclusion of rows after that process. The “N” in the box between two arrows corresponds to the resulting “N” after performing the process indicated by the blue arrow. *Unmet criteria were: birth from 2018 onwards, programmatic vaccination, vaccine administered, and dose according to the immunization schedule.

### Reconstruction of the indigenous status and macrozone of residence variables

In Chile, Indigenous peoples are also commonly referred to as *pueblos originarios* (“originary peoples”). The term *pueblos indígenas* (“Indigenous peoples”) is used in national legislation, including Act 19,253, and in the Spanish-language version of ILO Convention No. 169 (28). Indigenous status (0: non-Indigenous / 1: Indigenous) was consolidated using a union criterion: a child was classified as belonging to an Indigenous people if at least one of the combined sources (Birth records, NIR, RSH, or CONADI) recorded them as such (Supplementary Material 2). In addition, following a descent-based criterion (28), children whose mother was recorded as indigenous in any of the registries were also classified as indigenous. For visualization purposes, the national territory was grouped into six macrozones, from north to south, based on region of residence: Far North, Near North, Central, South-Central, South, and Southernmost (Supplementary Material 3).

### Statistical analysis

#### Variables

The variables of interest were indigenous status (non-Indigenous/Indigenous), date of immunization (day/month/year), residence (16 regions), and year of birth (5 categories). The anonymized unique identifier, recorded sex (male/female), vaccine (BCG/hexavalent/MMR), and dose by vaccine (single BCG dose, first MMR dose, and three hexavalent doses) were also selected.

#### Immunization coverage

For this study, immunization coverage was operationally defined as the proportion of individuals within each live-birth cohort who received the first dose of the vaccines of interest, stratified by indigenous status (Supplementary Material 4). A child was considered vaccinated when a vaccination date associated with the vaccine appeared in their record. The denominator is common to all vaccines within each cohort, allowing coverage to be compared across vaccines on the same population base. Coverage by sex and by macrozone of residence was obtained by restricting both the numerator and the denominator to the corresponding stratum.

#### Repeated time-to-event analysis

To assess vaccination timeliness in the indigenous population relative to the general population, compliance with the Ministry of Health programmatic doses scheduled up to 12 months of age was considered, with follow-up extending to 24 months, for 2019–2022 (2018 was excluded owing to an update in the programmatic schedule of the hexavalent vaccine). The following vaccination events of the schedule were defined: BCG and anti-hepatitis B in month 1, hexavalent at 2, 4, and 6 months, and MMR at 12 months. Given the follow-up time considered, compliance with the hexavalent booster dose at 18 months and the second MMR dose was not evaluated.

Because the vaccination process involves successive events for the same child that do not require strictly sequential risk sets, a marginal Cox model for recurrent events (Wei–Lin–Weissfeld, WLW) (29,30) was used. Follow-up time was defined as the time (in months) from birth to each vaccination event, modeling each event stratum from the origin. The general model for each child and vaccination milestone can be expressed as:

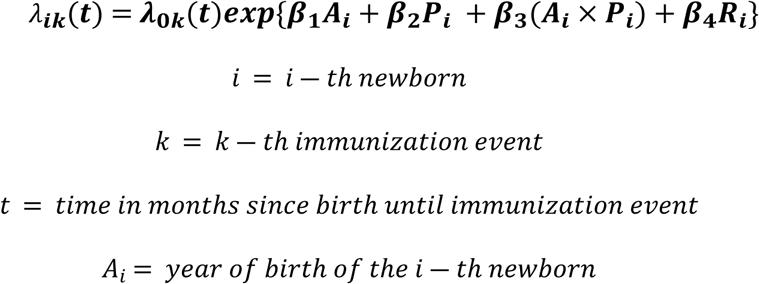

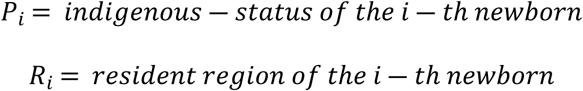

where λ_ik_ represents the marginal hazard of the i-th child experiencing the k-th vaccination event at time t; λ_0k_ represents the baseline hazard of the k-th vaccination event at time t; β_1_ is the coefficient associated with the year of birth covariate (reference category: 2019); β_2_ is the coefficient associated with the indigenous status; β_3_ is the coefficient associated with the interaction between year and indigenous status; β_4_ is the coefficient associated with the region of residence (reference category: Metropolitan Region). Thus, the baseline hazard was estimated for each vaccination event through stratification, allowing the temporal dynamics of compliance to differ across events. The model assumes a coefficient vector common to all events, whereas the baseline level varies between them. Within-child correlation among vaccination milestones was handled using a robust variance estimator.

#### Sensitivity analysis

The fitted model was determined in two phases. First, for computational efficiency, a 10% sample of the population was drawn by random sampling with proportional allocation by indigenous status, year, and region of residence. Six models of varying complexity were fitted to this sample (Supplementary Material 5). Hazard ratios (HR) and their 95% confidence intervals (95% CI) were obtained for each model. Four of six models yielded interpretable estimates. The remaining models, which included region and interaction terms, generated strata with too few observations and imprecise estimates. Final model selection considered the effects of the covariates on immunization, as well as the stability of coefficient estimates and their standard errors when additional terms were included. The selected model was fitted to the full population. All calculated 95% CIs contained the HR point estimate from the sample, validating the sample analysis (Supplementary Material 6).

## Results

### Cohort description

Between 2018 and 2022, 994,278 newborns received immunization against the study pathogens (Table 2), and their indigenous status variable was reconstructed from the various administrative sources (Table 3). The size of each birth cohort decreased steadily from 2018 to 2021 (221,730 and 177,254, respectively). The sex distribution was stable across all cohorts (49% female and 51% male), with a total of 99 cases with no recorded sex. Most births occurred in the Central macrozone (Supplementary Material 3), which accounted for 57% of births in concordance with the population that lived in that macrozone, decreasing from 58% in 2018 to 55% in 2022. Conversely, the share of births in the Far North macrozone increased from 7.2% to 8.1% between 2018 and 2022. BCG vaccine coverage was 92% over the period, with the lowest level in 2018 (89%). Hexavalent vaccine coverage was 98% in all years with available records. MMR vaccination showed the largest change in coverage, decreasing from 93% in 2020 to 84% in 2021.Comparison of indigenous status across registries

**Table 2.**
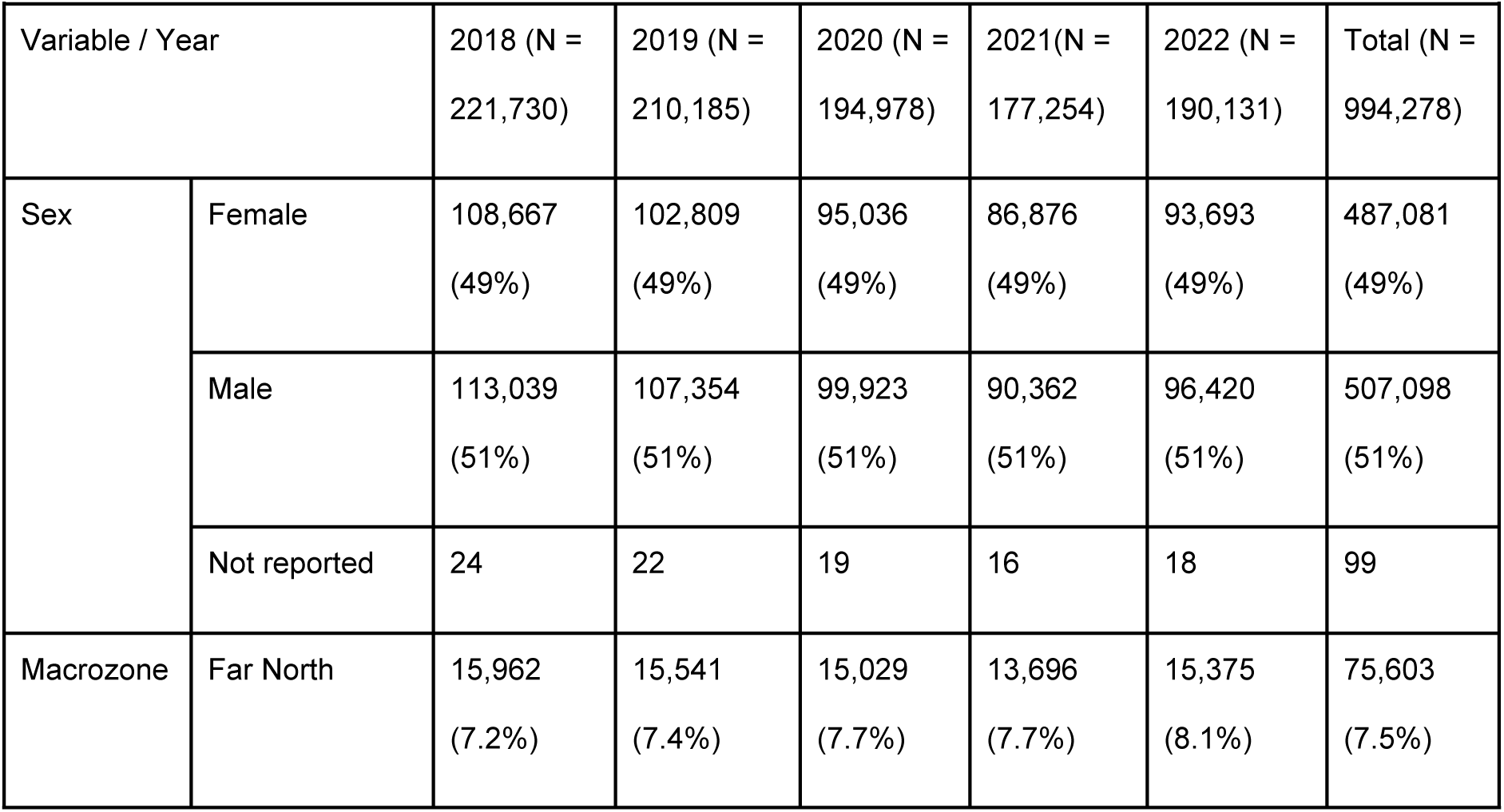
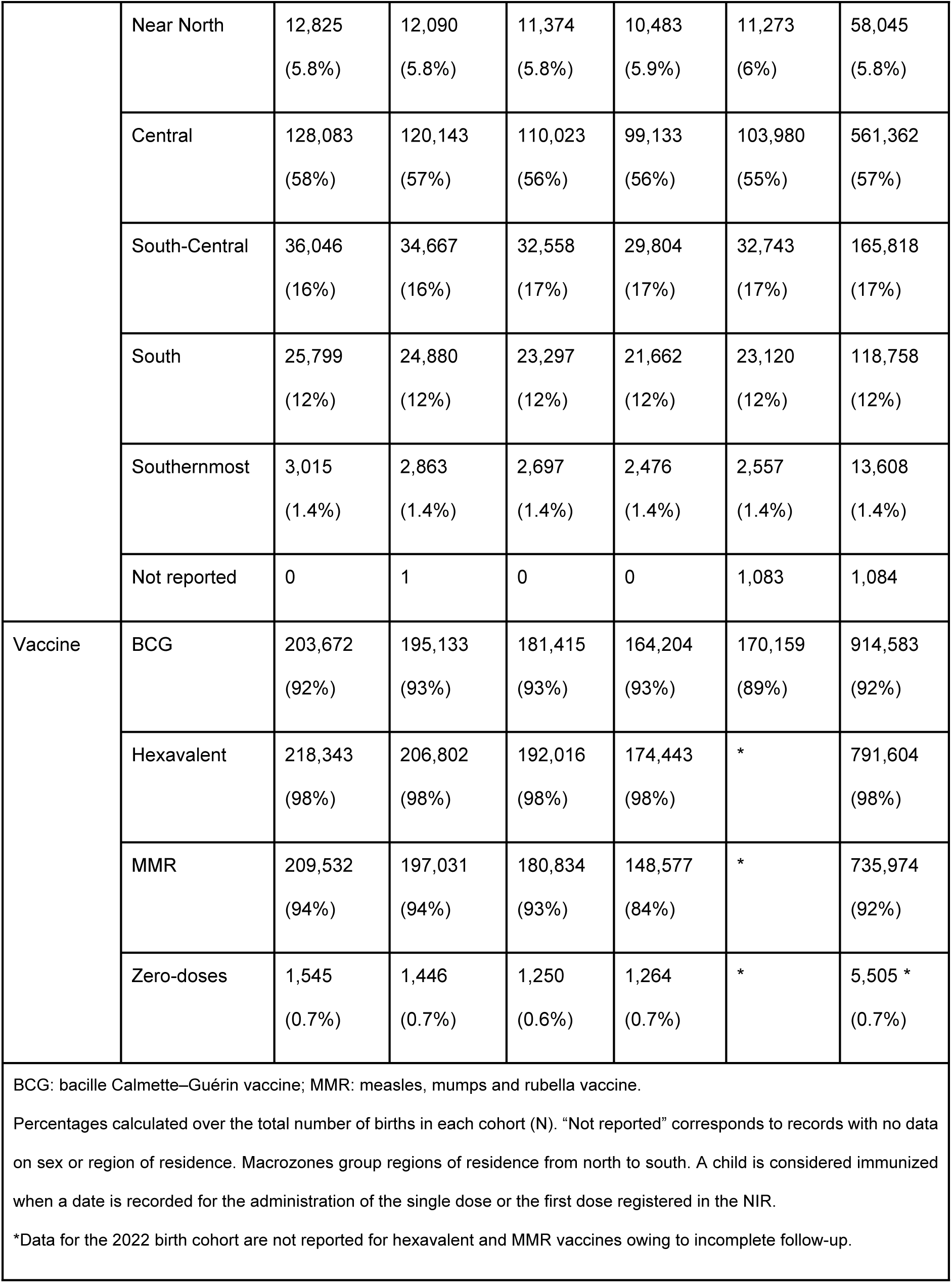
Cohort description.

| Variable / Year |  | 2018 (N = 221,730) | 2019 (N = 210,185) | 2020 (N = 194,978) | 2021(N = 177,254) | 2022 (N = 190,131) | Total (N = 994,278) |
|---|---|---|---|---|---|---|---|
| Sex | Female | 108,667 (49%) | 102,809 (49%) | 95,036 (49%) | 86,876 (49%) | 93,693 (49%) | 487,081 (49%) |
|  | Male | 113,039 (51%) | 107,354 (51%) | 99,923 (51%) | 90,362 (51%) | 96,420 (51%) | 507,098 (51%) |
|  | Not reported | 24 | 22 | 19 | 16 | 18 | 99 |
| Macrozone | Far North | 15,962 (7.2%) | 15,541 (7.4%) | 15,029 (7.7%) | 13,696 (7.7%) | 15,375 (8.1%) | 75,603 (7.5%) |
|  | Near North | 12,825 (5.8%) | 12,090 (5.8%) | 11,374 (5.8%) | 10,483 (5.9%) | 11,273 (6%) | 58,045 (5.8%) |
|  | Central | 128,083 (58%) | 120,143 (57%) | 110,023 (56%) | 99,133 (56%) | 103,980 (55%) | 561,362 (57%) |
|  | South-Central | 36,046 (16%) | 34,667 (16%) | 32,558 (17%) | 29,804 (17%) | 32,743 (17%) | 165,818 (17%) |
|  | South | 25,799 (12%) | 24,880 (12%) | 23,297 (12%) | 21,662 (12%) | 23,120 (12%) | 118,758 (12%) |
|  | Southernmost | 3,015 (1.4%) | 2,863 (1.4%) | 2,697 (1.4%) | 2,476 (1.4%) | 2,557 (1.4%) | 13,608 (1.4%) |
|  | Not reported | 0 | 1 | 0 | 0 | 1,083 | 1,084 |
| Vaccine | BCG | 203,672 (92%) | 195,133 (93%) | 181,415 (93%) | 164,204 (93%) | 170,159 (89%) | 914,583 (92%) |
|  | Hexavalent | 218,343 (98%) | 206,802 (98%) | 192,016 (98%) | 174,443 (98%) | * | 791,604 (98%) |
|  | MMR | 209,532 (94%) | 197,031 (94%) | 180,834 (93%) | 148,577 (84%) | * | 735,974 (92%) |
|  | Zero-doses | 1,545 (0.7%) | 1,446 (0.7%) | 1,250 (0.6%) | 1,264 (0.7%) | * | 5,505 * (0.7%) |

BCG: bacille Calmette–Guérin vaccine; MMR: measles, mumps and rubella vaccine.
Percentages calculated over the total number of births in each cohort (N). “Not reported” corresponds to records with no data on sex or region of residence. Macrozones group regions of residence from north to south. A child is considered immunized when a date is recorded for the administration of the single dose or the first dose registered in the NIR.
\*Data for the 2022 birth cohort are not reported for hexavalent and MMR vaccines owing to incomplete follow-up.

**Table 3.** Percentage of indigenous identification by year, according to each sourc.

| Year | Combined status | MINSAL status (newborn) | RSH status (newborn) | CONADI status (mother) | RSH status (mother) |
|---|---|---|---|---|---|
| 2018 | 13.65% | 0.18% | 9.25% | 6.73% | 8.84% |
| 2019 | 14.14% | 1.45% | 9.50% | 6.84% | 8.94% |
| 2020 | 14.78% | 2.40% | 10.14% | 6.90% | 9.05% |
| 2021 | 14.77% | 2.49% | 9.70% | 6.96% | 9.23% |
| 2022 | 14.34% | 2.35% | 8.51% | 7.16% | 9.12% |
| Average | 14.34% | 1.77% | 9.42% | 6.90% | 9.04% |

MINSAL: Ministry of Health; RSH: Social Household Registry; CONADI: National Indigenous Development Corporation.
Percentage of newborns in each cohort with indigenous status according to each registry. Combined status classifies as indigenous every newborn identified in at least one of the sources, either through their own unique identifier or through their mother (descent-based criterion).

The indigenous status variable showed different levels of completeness in the study population across registries. In the health records, reporting for the study years was below 2.5%; in the Social Household Registry, reported indigenous status exceeded 8% over the same period, while maternal indigenous status recorded in CONADI exceeded 6%. The variable reconstructed from all sources exceeded 13% in every year (Table 3).

### Coverage by vaccine

Immunization coverage in children under 2 years of age remained high throughout the study period, with pathogen-specific patterns (Figure 2 and Supplementary Material 7). Hexavalent vaccination showed the highest and most stable coverage, exceeding 94% in both the indigenous and non-indigenous groups in all years, with differences of less than 1 percentage point between them. BCG coverage remained stable at around 95% in the indigenous population and 90% in the non-indigenous population. MMR coverage, by contrast, declined steadily in both groups, from 95.29% in indigenous and 94.37% in non-indigenous children in 2018 to 85.51% and 83.52% in 2021, respectively. This decline is similar to that observed in other countries during the COVID-19 pandemic and could be related to the need to commute to receive the vaccine, which widened the MMR vaccination gap between the two groups by 1.04 percentage points over that period (31).

**Figure 2.**
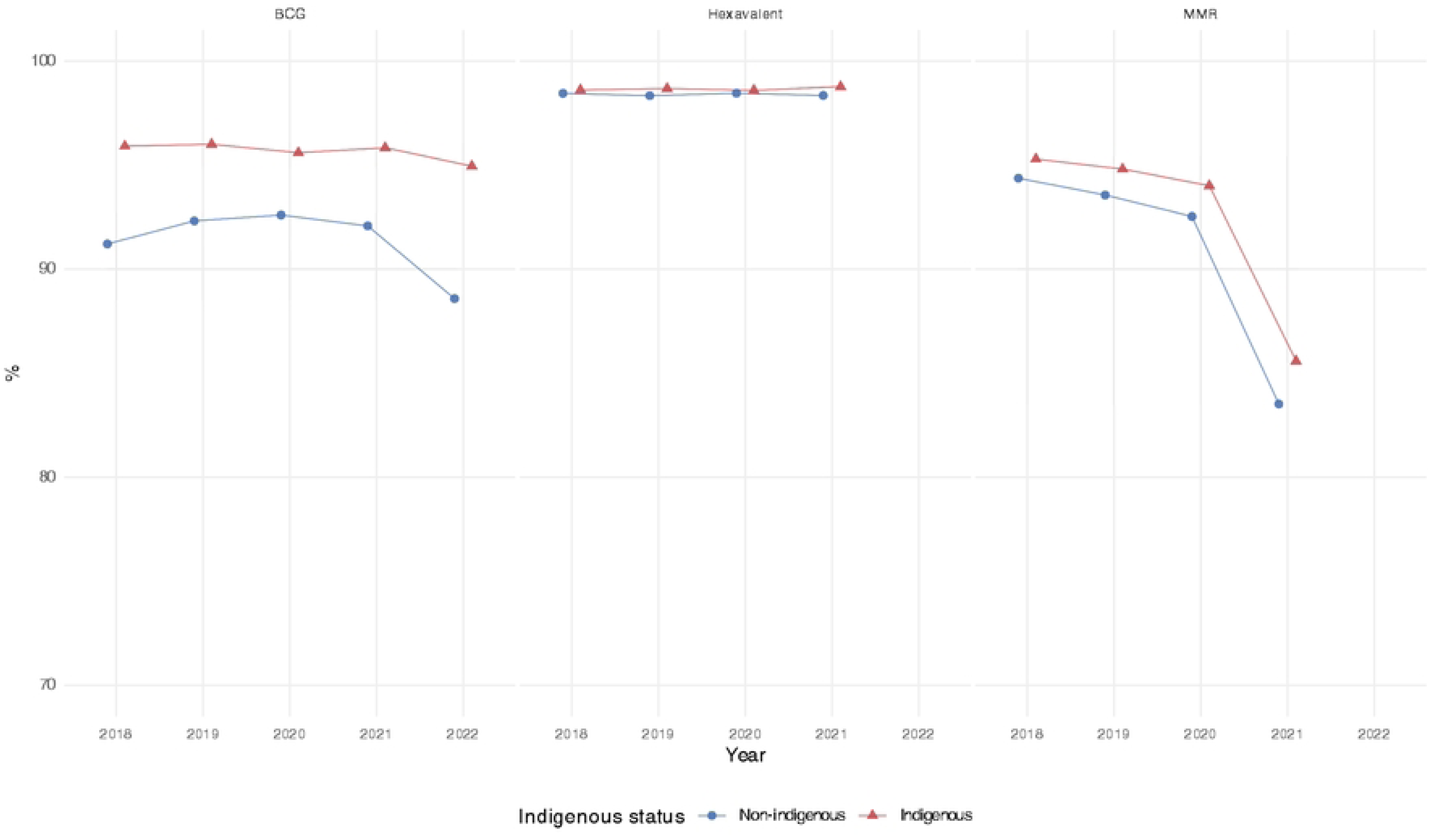
Immunization coverage by year, according to indigenous status and vaccine. BCG: bacille Calmette–Guérin vaccine; MMR: measles, mumps and rubella vaccine. Immunization coverage by year, according to indigenous status and vaccine administered. Coverage considers the administration of the first dose of each vaccine. Red triangles: coverage in the population belonging to an indigenous people; blue dots: coverage in the non-Indigenous population. Vaccination records for the MMR and hexavalent vaccines are not included for 2022 owing to insufficient follow-up of the cohort

Vaccination coverage against all three pathogens and in all years analyzed was higher in the indigenous than in the non-indigenous population (Figure 2 and Supplementary Material 8). The magnitude of this difference varied by vaccine: it was smallest for hexavalent (0.16 to 0.42 percentage points), intermediate for MMR (0.92 to 2.06 percentage points), and largest for BCG, reaching 4.7 percentage points in 2018 and remaining at around 3 percentage points until 2021.

### Immunization coverage by geographic zone

Disaggregation by zone showed that the differences observed at the national level are not homogeneous (Figure 3 and Supplementary Material 9). The indigenous population had higher BCG immunization coverage in all six zones, with an ascending north–south gradient: mean coverage over the period was 91.82% in the Far North and 97.64% in the Southernmost zone. This gradient was also observed in the non-indigenous population, with mean coverage of 84.21% and 95.37% in the same zones. The immunization gap between groups was largest in the Far North, where it reached 5.21 percentage points in 2018 and increased to 8.39 percentage points in 2021, with a mean of 7.60 percentage points over the whole period. Moreover, in this zone, BCG coverage in the non-indigenous population declined steadily from 87.42% in 2018 to 83.71% in 2021, whereas in the rest of the country it remained stable or increased. Conversely, immunization gaps were smallest in the South and Southernmost zones, where the mean gap between groups was 2.41 and 2.26 percentage points, respectively.

**Figure 3.**
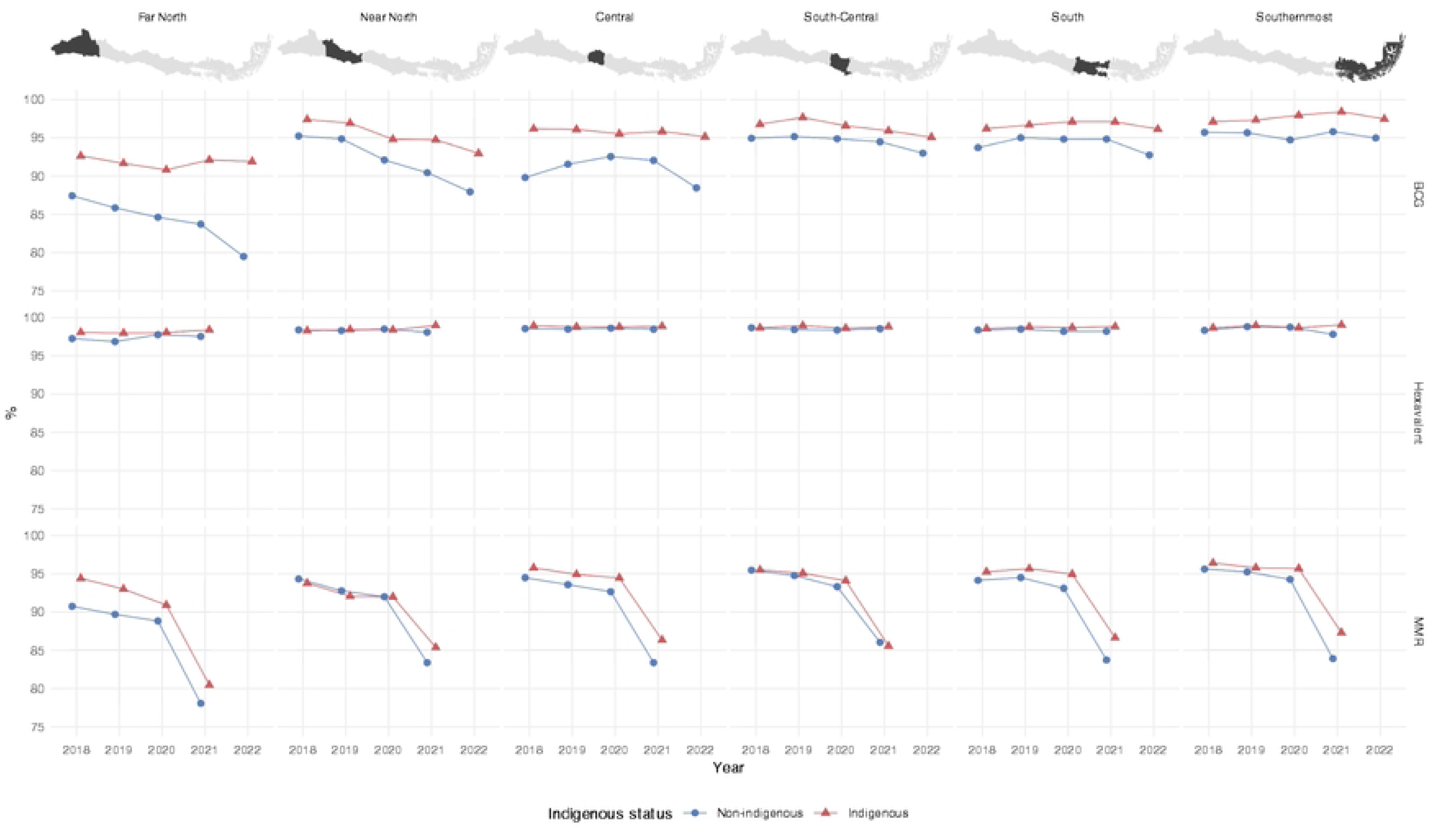
Immunization coverage by year in each macrozone, according to indigenous status and vaccine. BCG: bacille Calmette–Guérin vaccine; MMR: measles, mumps and rubella vaccine. Immunization coverage by geographic macrozone, by year, indigenous status, and vaccine administered. The regions comprising each zone are: Far North: Arica y Parinacota, Tarapacá, and Antofagasta; Near North: Atacama and Coquimbo; Central: Valparaíso, Metropolitana, and O’Higgins; South-Central: Maule, Biobío, and Ñuble; South: Araucanía, Los Lagos, and Los Ríos; Southernmost: Aysén and Magallanes (Supplementary 3). Coverage considers the administration of the first dose of each vaccine. Red triangles: coverage in the population belonging to an indigenous people; blue dots: coverage in the general population. Vaccination records for the MMR and hexavalent vaccines are not included for 2022 owing to insufficient follow-up of the cohort.

Hexavalent coverage remained above 97% (Figure 3 and Supplementary Material 9) in all zones and in both groups, with a mean difference between groups of less than 0.80 percentage points over the whole period. The largest difference was observed in the Near North (0.76 percentage points), while in the remaining zones differences between groups ranged from 0.19 to 0.41 percentage points.

The national decline in MMR coverage was observed in all six zones and in both groups, indicating a widespread territorial phenomenon rather than one confined to a particular zone. The largest drop occurred in the Far North, where coverage fell by 13.93 percentage points in the indigenous population and by 12.7 percentage points in the non-indigenous population between 2018 and 2021, reaching the lowest values in the country (80.45% and 78.04%, respectively). In the South-Central zone, the difference between groups reversed in 2021, with coverage of 84.71% in the indigenous population versus 85.07% in the non-indigenous population; this was the only zone where such a reversal was observed.

### Time-to-immunization model

The WLW model showed that the indigenous population reached vaccination milestones earlier than the non-indigenous population (Figure 4). In the reference cohort (2019), the HR associated with indigenous status was 1.060 (95% CI 1.052-1.068) (Supplementary Material 10), indicating a higher instantaneous rate of milestone completion within the same region of residence. Cohorts after 2019 showed earlier milestone completion (Supplementary Material 10): HR = 1.223 (95% CI 1.217-1.228) in 2020, 1.167 (95% CI 1.161-1.172) in 2021, and 1.152 (95% CI 1.147-1.158) in 2022. The interaction terms indicated that the advantage of the indigenous population was not constant over the period, probably influenced by the COVID-19 pandemic: it was smaller in the 2020 cohort (0.977; 95% CI 0.966-0.988), not appreciably modified in 2021 (1.011; 95% CI 1.000-1.022), and larger in 2022 (1.049; 95% CI 1.037-1.060). The joint effect of indigenous status in the 2022 cohort corresponded to an HR = 1.112 relative to the non-indigenous population of the same cohort.

**Figure 4.**
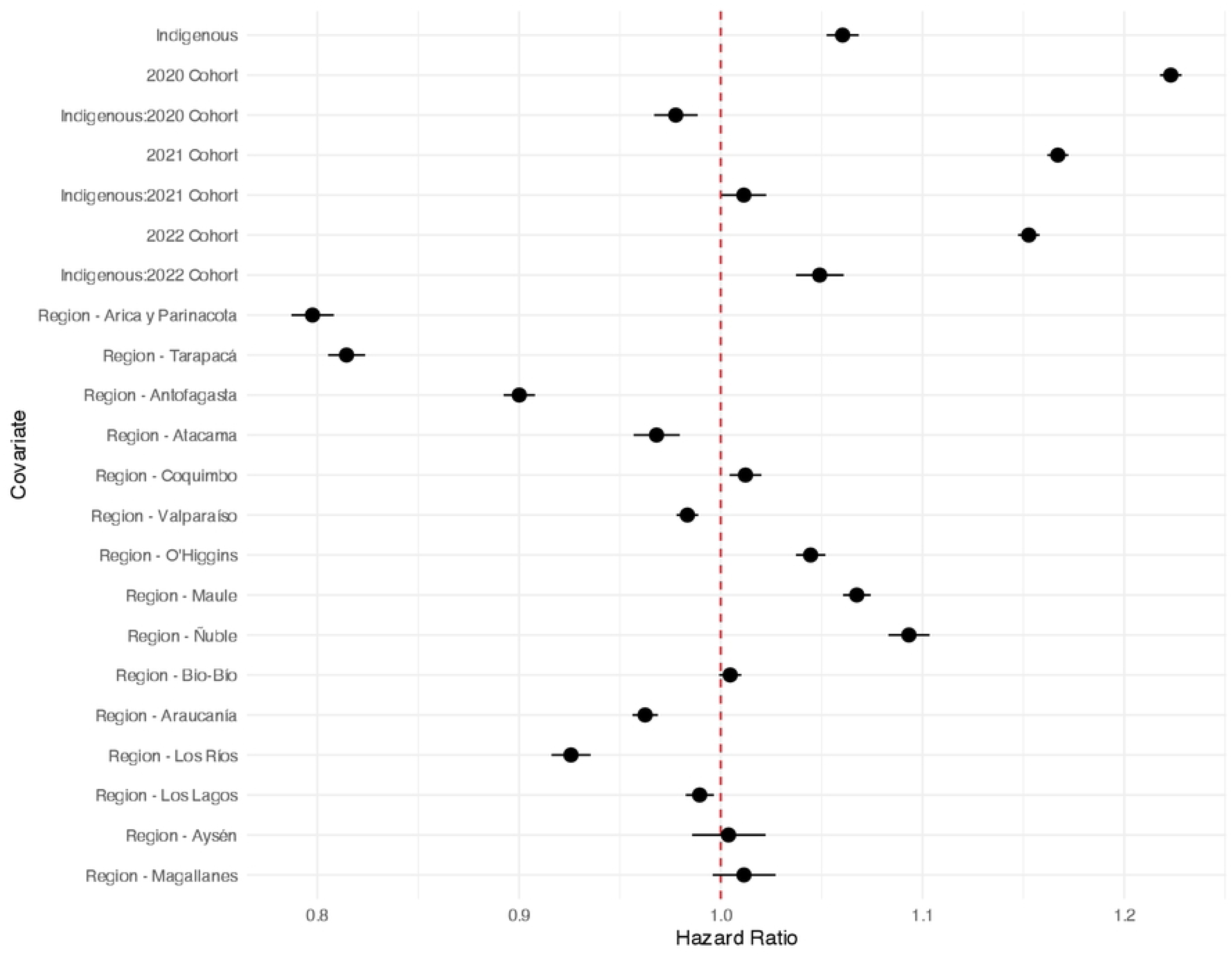
Forest plot of hazard ratios and 95% confidence intervals; Wei, Lin, and Weissfeld (WLW) model. The dashed vertical line indicates the null value of the hazard ratio (HR = 1); HR values greater than 1 indicate earlier milestone completion. Horizontal lines around each HR indicate the limits of the 95% confidence interval, calculated using robust (sandwich) standard errors. Reference categories: non-indigenous status, 2019 cohort, and Metropolitan Region. Regions are ordered from north to south. Model stratified by vaccination milestone.

Region of residence, in turn, was heterogeneously associated with time to immunization, taking the Metropolitan Region as reference (Supplementary Material 10). The lowest HRs were observed in the far-northern regions: Arica y Parinacota (0.797; 95% CI 0.787-0.808), Tarapacá (0.814; 95% CI 0.805-0.823), and Antofagasta (0.900; 95% CI 0.892-0.907), indicating later milestone completion. At the other end, Ñuble (1.093; 95% CI 1.083-1.103), Maule (1.067; 95% CI 1.060-1.074), and O’Higgins (1.044; 95% CI 1.037-1.051) showed the earliest completion. The Coquimbo, Biobío, Aysén, and Magallanes regions did not differ appreciably from the Metropolitan Region, with confidence intervals that included or were very close to the null value (HR = 1). The widest intervals corresponded to Aysén and Magallanes, consistent with their smaller population size.

### Cumulative probability of vaccination

The cumulative probability curves predicted by the WLW model show that, when newborns are vaccinated, completion of each programmatic vaccination event is similar in both groups (Figure 5). For each event and cohort, completion was concentrated in the interval immediately after the age scheduled in the vaccination calendar: the cumulative probability rose sharply in the month corresponding to the programmatic milestone, reaching a plateau within the following months. The concentration of timely completion decreased progressively for events scheduled at later ages: for the month-1 events (BCG and hepatitis B vaccine) and the month-2 event, the rise was vertical, indicating timely completion, whereas for the month-6 and month-12 events completion was spread over several months. This pattern was consistent in both groups and may reflect that the month-6 and month-12 doses fall after the 24-week Chilean postnatal leave period (32).

**Figure 5.**
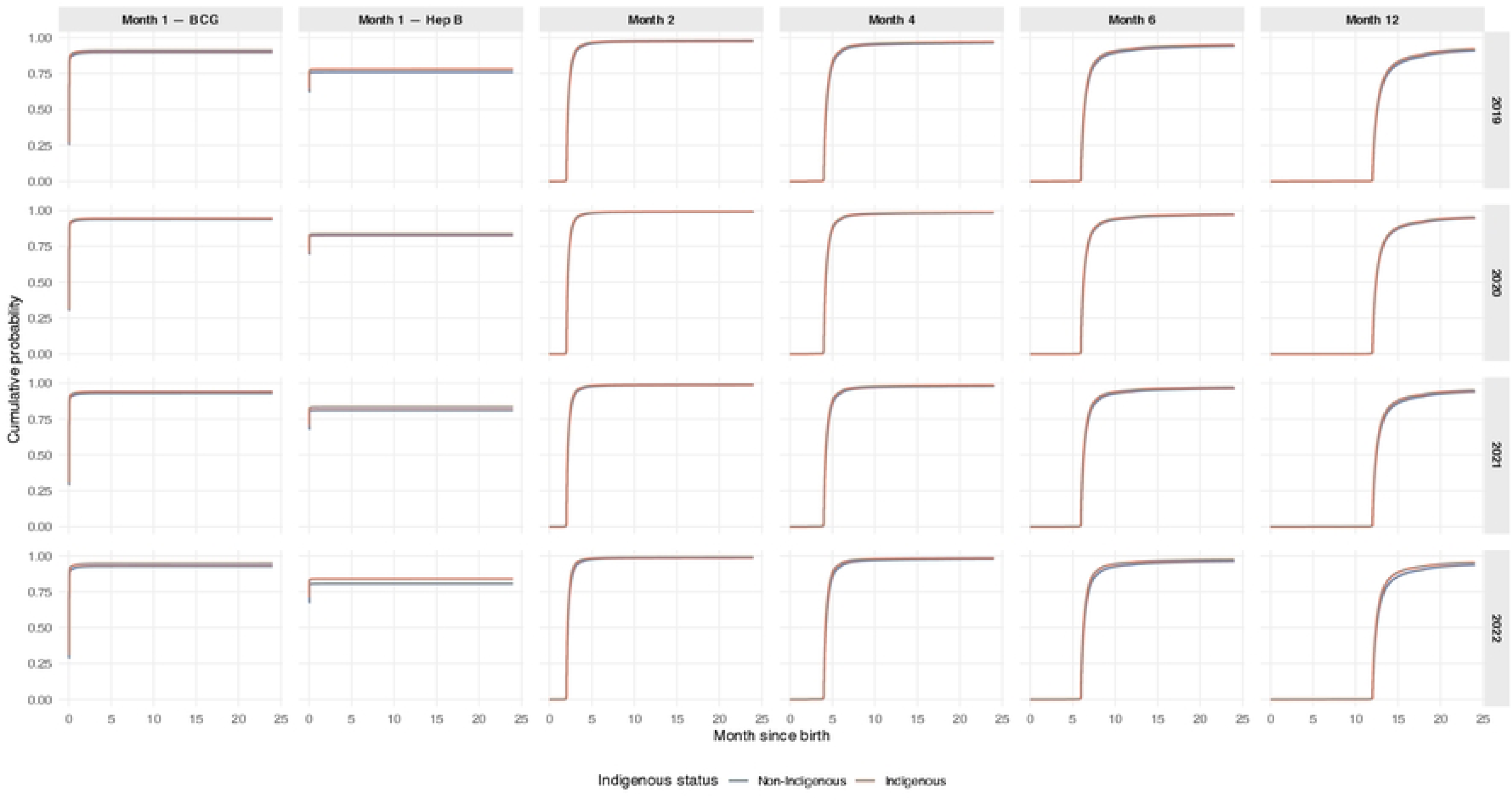
Cumulative probability of vaccination by milestone, according to indigenous status. BCG: bacille Calmette–Guérin vaccine; Hep B: hepatitis B vaccine Predicted profiles adjusted for region of residence. Cohorts 2019–2022. Each column corresponds to a milestone of the schedule; each row, to a birth cohort.

The cumulative probability at the plateau differed between vaccination events. The month-2 and month-4 events (hexavalent) reached the highest values, close to 0.98, whereas the hepatitis B event showed the lowest value, around 0.83 in all four cohorts. The month-12 event (MMR) showed the most gradual rise, with a plateau stabilizing at around 24 months of age.

## Discussion

In the cohort of 994,278 live births between 2018 and 2022, record linkage enabled substantial expansion of Indigenous status identification from 1.77% of children in health sources to 14.34% in the consolidated records. Across the cohorts and vaccines analyzed, the population identified as Indigenous had national coverage similar to or higher than that of the group identified as non-Indigenous. Differences favoring the Indigenous population were small for the first dose of the hexavalent and MMR vaccines, and more pronounced for BCG. The time-to-vaccination analysis showed slightly earlier milestone completion in the Indigenous population, although this association varied across cohorts and the cumulative probability of vaccination was similar between groups for most doses. These results coexisted with relevant territorial differences: the northern regions showed later milestone completion, and the Far North macrozone had some of the lowest coverage levels, especially for MMR.

The coverage achieved among Indigenous children is consistent with the broad reach of the National Immunization Program and work carried out by the vaccination teams to reach every child. Vaccination in maternity wards, regular contact with primary care during well-child visits, and the PESPI strategy to promote access and cultural relevance offer plausible mechanisms to explain this result and the timeliness of most doses (6,33). In particular, the high coverage of the first hexavalent dose and the absence of a relevant gap between groups could be related to its administration as part of the hexavalent vaccine during infant check-ups (34). Likewise, reminders and the active search for children with pending schedules could contribute to vaccination continuity, consistent with qualitative evidence highlighting the role of follow-up by health services (35).

According to the CASEN 2022 survey (36-38), enrollment in FONASA (the Chilean public health insurance system) reaches 86.4% among people belonging to Indigenous peoples (39), vs. 79.7% in the general population (40,41). This difference makes it pertinent to consider contact with the public health network as a possible factor associated with the receipt of preventive services. In terms of equity, the results indicate that the population identified as Indigenous was not disadvantaged for the vaccines analyzed. This pattern contrasts with the international literature, which has documented a higher prevalence of zero-dose children in ethnic minority groups and lower coverage of maternal and child health services among Indigenous populations in Latin America and the Caribbean (4,15). The similar or higher national coverage observed in the Indigenous population in Chile is therefore a relevant finding for the region. However, the differences found across vaccines and territories reinforce the need to monitor equity beyond national averages, using data disaggregated by ethnicity (42), and do not rule out gaps in the experience of care or unfavorable situations in specific subgroups and territories, as observed in other contexts.

Incorporating the birth cohort and its interaction with Indigenous status showed that the difference favoring the Indigenous population in time to vaccination narrowed in 2020 relative to 2019 and widened in 2022. These variations should be interpreted in the context of the disruptions to routine childhood vaccination documented internationally during the COVID-19 pandemic (43,44), which, depending on the infant’s age, may have affected different milestones of the vaccination schedule. In addition, the higher instantaneous rate of milestone completion in later cohorts coexisted with lower MMR coverage in both groups, which requires coverage and timeliness to be interpreted jointly for each milestone.

Differences between vaccines help to interpret the scope of the results. The decline in MMR coverage in both groups and its more dispersed receipt after the scheduled age reveal a challenge for vaccination continuity. In addition, the absence of a relevant gap in the first dose of the hexavalent vaccine may reflect the routine operation of infant check-ups and vaccination rather than a specific decision about this antigen. As a complementary hypothesis, the perceived severity of poliomyelitis sequelae could favor acceptance of the vaccine. Qualitative studies in other contexts have identified lasting disability as a relevant concern in parental vaccination decisions (45).

The hepatitis B vaccine dose administered within the first 24 hours of life to prevent mother-to-child transmission showed a cumulative probability of vaccination close to 0.83 in both groups, with a small difference favoring the Indigenous population. Its lower recorded receipt relative to other milestones should be interpreted considering its universal introduction in 2019 (46,47), as this cohort includes births prior to its incorporation; however, this explanation is insufficient, since national reports show coverage above 90% during the studied period (48). Before considering this result a vaccination gap, possible recording problems that may have prevented its inclusion in this database should be verified by RNI, such as deferral of immunization in cases of prematurity.

BCG showed the largest difference favoring the Indigenous population, although in the Far North both groups had lower coverage and later milestone completion. Notably, the regions of this macrozone have the highest tuberculosis incidence rates in the country (49). Since this vaccine is usually administered in the maternity ward, examining perinatal care and recording processes is a priority. The difference between groups could also be influenced by the presence of children of migrant parents in the comparison group. The high proportion of migrants in Tarapacá, Antofagasta, and Arica y Parinacota—13.1% in 2023 (41,50)—makes it pertinent to explore this possibility. A qualitative study conducted in Chile describes informational, linguistic, and administrative barriers; fear related to migration status; experiences of discrimination; and economic and work constraints that may hinder migrant families’ access to services, while also reporting a favorable view of free vaccination (35). Likewise, family mobility may affect the continuity of vaccination schedules, while the lack of vaccination records and of coordination between services makes it difficult to reconstruct the doses received along the migration journey (51). These findings point to future research on access and recording, but their contribution to the differences observed for BCG cannot be established in this cohort, which had no information on parental migration status or mobility trajectories.

The limitations of the study relate to the information available in the administrative sources. Linkage expanded the identification of Indigenous status beyond the underreporting in health records; however, the resulting classification depends on the information present in those sources. For children without their own identification, maternal information was used, without equivalent paternal information, which may lead to misclassification. A second limitation is residual confounding: adjustment for region and cohort does not account for differences in rurality, socioeconomic position, migration status, health insurance, distance to health facilities, or use of primary care. Thus, the controlled factors do not capture all territorial heterogeneity in access to and availability of services. Consequently, the associations observed should not be interpreted as causal effects of Indigenous status or attributed to the cultural characteristics of families. Furthermore, the completeness and consistency of birth and vaccination records may also affect the estimates. Although their integration made it possible to link a reference population with its immunization events, omissions in the sources may prevent some doses from being recovered, potentially unequally between groups. Therefore, the absence of a recorded dose does not allow a conclusive distinction between non-administration and lack of recording. Differences in available follow-up also limit comparisons between cohorts, especially for milestones scheduled at later ages and for the 2022 cohort. For this reason, the hexavalent and MMR vaccines coverage presented does not allow schedule completion to be assessed; thus, the study could not evaluate complete schedules, but only the doses scheduled for the first year of life.

Despite these limitations, the study makes relevant contributions to the study of immunization in Indigenous early childhood. Linkage of the births, NIR, Social Household Registry, and CONADI databases made it possible to recover Indigenous status information that an isolated health registry would have left invisible, and to build a population-based dataset to compare coverage and timeliness. This procedure can be adapted to monitor other Indigenous health indicators when identification is incomplete. Its usefulness depends on reliable identifiers, explicit classification rules, and ongoing assessment of source quality.

In public health terms, the findings support the systematic integration of registries to monitor immunization coverage and timeliness by Indigenous status, cohort, and territory. For this cohort of children who could not yet declare their own Indigenous status—and given the incomplete information in health records—linkage with other sources and maternal information made it possible to approximate an identification that could not be obtained directly. Registry integration can support the identification of pending doses and delays, as well as the review of care and recording processes in maternity wards and primary care. Its implementation should be understood as an approximation for epidemiological analyses; it should not be equated with an individual declaration of Indigenous status, nor should it replace self-identification as the main mechanism for recording Indigenous status in the health system. Thus, integration is a temporary solution that must be accompanied by improved recording of Indigenous status in the NIR.

Future research should prioritize the northern regions through regional and municipal-level analyses that incorporate rurality, mobility, socioeconomic conditions, and service availability. It would also be pertinent to examine each dose by its scheduled date and its relationship to the different stages of the pandemic and the recovery of health services. Likewise, linkage with health facility data would allow vaccination and perinatal recording processes to be evaluated, while qualitative studies with families and health teams would help to understand the barriers to and facilitators of schedule continuity. Further developments include sensitivity analyses with different definitions of Indigenous status, assessments of schedule completion, and models that explicitly represent the sequence between doses. Analyses by recorded sex may complement this characterization; the study of gender, unidentified Indigenous affiliations, and migration trajectories will require sources appropriate to those dimensions.

Overall, the vaccines studied reached comparable or higher coverage in the population identified as Indigenous, with slightly earlier milestone completion, and with variations across cohorts and territories. The lower probability of the hepatitis B birth dose, the decline in MMR coverage, and the territorial differences point to priority areas for further research. Improving the recording of Indigenous status and using linked data for population-level diagnosis will strengthen equity monitoring and guide responses tailored to local needs.

## Acknowledgments

This work was supported by the School of Public Health, Universidad de Chile, through the Internal Research Fund Project ESP under the grant "Health data in Indigenous peoples and migrant populations in Chile: evaluation of records and characterisation" (*Datos de salud en pueblos originarios y población migrante en Chile: evaluación de registros y caracterización*, FII-2023-01), https://doi.org/10.5281/zenodo.18623317. The authors thank the Department of Statistics and Health Information (DEIS, Departamento de Estadísticas e Información en Salud) and the Department of Health, Indigenous Peoples and Interculturality (*Departamento de Salud, Pueblos Indígenas e Interculturalidad*) of the Chilean Ministry of Health for providing the administrative data sets used in this study. Access to these records made it possible to examine childhood immunization by Indigenous status in Chile.

## Data availability statement

Statistical code and aggregated datasets generated or analyzed during this study are publicly available at https://github.com/[***]^1^. Individual-level data are not publicly available due to privacy and confidentiality regulations, but may be obtained upon reasonable request through the Chilean Ministry of Health’s Transparency Portal (https://www.portaltransparencia.cl/PortalPdT/).

## Supporting information captions

Supplementary Material 1: Complete flowchart diagram of data management.

Supplementary Material 2: Combined indigenous-status algorithm

Supplementary Material 3: Chilean Macrozones

Supplementary Material 4: Immunization coverage by sex and region

Supplementary Material 5: Adjusted WLW survival models

Supplementary Material 6: Model 5, population and 10% sample HR forest plot

Supplementary Material 7: Coverage gaps between groups by pathogen, macrozone, and year

Supplementary Material 8: Mean immunization coverage rates by pathogen and macrozone

Supplementary Material 9: Differences in mean coverage between groups by macrozone and pathogen

Supplementary Material 10: HR estimation and 95% CI from WLW model.

## References

1. Organización Panamericana de la Salud. Política Sobre Etnicidad y Salud. 29° Conferencia Sanitaria Panamericana. Washington, D.C.; 2017.

2. Anderson I, Robson B, Connolly M, Al-Yaman F, Bjertness E, King A, et al. Indigenous and tribal peoples’ health (The Lancet–Lowitja Institute Global Collaboration): a population study. The Lancet. 2016 Jul;388(10040):131–57. doi:10.1016/S0140-6736(16)00345-7

3. Garza M, Abascal Miguel L. Health disparities among indigenous populations in Latin America: a scoping review. Int J Equity Health. 2025 Apr 30;24(1):119. doi:10.1186/s12939-025-02495-2

4. Mesenburg MA, Restrepo-Mendez MC, Amigo H, Balandrán AD, Barbosa-Verdun MA, Caicedo-Velásquez B, et al. Ethnic group inequalities in coverage with reproductive, maternal and child health interventions: cross-sectional analyses of national surveys in 16 Latin American and Caribbean countries. Lancet Glob Health. 2018 Aug;6(8):e902–13. doi:10.1016/S2214-109X(18)30300-0 PubMed PMID: 30012271.

5. Organización Panamericana de la Salud. Estrategia y plan de acción sobre etnicidad y salud 2019-2025. [Internet]. 2019 [cited 2026 Nov 6]. Available from: https://iris.paho.org/handle/10665.2/51745

6. Ministerio de Salud. Programa Especial Salud Pueblos Indígenas. Subsecretaría Redes Asistenciales [Internet]. Chile: DIPRES; 2000 [cited 2023 Sep 26]. Available from: http://www.dipres.gob.cl/597/articles-212527_doc_pdf1.pdf

7. Ministerio de Salud, Banco Mundial. Plan para Pueblos Indígenas. Ministerio de Salud [Internet]. 2017 [cited 2026 Nov 6]. Available from: https://www.minsal.cl/wp-content/uploads/2017/04/PPI-_Chile_HESSP-7-de-abril-2017-MINSAL-OK.pdf

8. Boccalini S. Value of Vaccinations: A Fundamental Public Health Priority to Be Fully Evaluated. Vaccines (Basel). 2025 Apr 29;13(5). doi:10.3390/vaccines13050479 PubMed PMID: 40432091.

9. Organización Panamericana de la Salud. Tablero de Inmunización de Rutina [Internet]. 2026 [cited 2026 Nov 6]. Cobertura de inmunización subnacional. Available from: https://paho-cim-coberturas-subnacionales-americas.share.connect.posit.cloud

10. Pan American Health Organization. PAHO [Internet]. 2026 [cited 2026 Nov 19]. PAHO urges countries to step up efforts to stop measles outbreaks and move towards elimination in the Americas. Available from: https://www.paho.org/en/news/17-11-2026-paho-urges-countries-step-efforts-stop-measles-outbreaks-and-move-towards

11. Organización Panamericana de la Salud. Las estimaciones de la OMS y UNICEF muestran que la vacunación de rutina ha recuperado en las Américas, pero la disminución de la cobertura contra el sarampión deja a las comunidades vulnerables a brotes [Internet]. 2026 [cited 2026 Nov 6]. Available from: https://www.paho.org/es/noticias/15-7-2026-estimaciones-oms-unicef-muestran-que-vacunacion-rutina-ha-recuperado-americas

12. UNICEF, WHO. Global childhood immunization coverage inches forward despite conflict and hesitancy [Internet]. 2026 [cited 2026 Nov 6]. Available from: https://www.who.int/news/item/15-07-2026-global-childhood-immunization-coverage-inches-forward-despite-conflict-and-hesitancy---unicef--who

13. UNICEF. Immunization regional snapshots [Internet]. 2025 [cited 2026 Nov 6]. Available from: https://data.unicef.org/resources/regional-immunization-snapshots/

14. Machado FCG, Ferron MM, Barddal MT da M, Nascimento LA, Rosalen J, Avelino-Silva VI. COVID-19 vaccination, incidence, and mortality rates among indigenous populations compared to the general population in Brazil: Describing trends over time. The Lancet Regional Health - Americas. 2022 Sep;13:100319. doi:10.1016/j.lana.2022.100319

15. Cata-Preta BO, Santos TM, Wendt A, Hogan DR, Mengistu T, Barros AJD, et al. Ethnic disparities in immunisation: analyses of zero-dose prevalence in 64 countries. BMJ Glob Health. 2022 May;7(5):e008833. doi:10.1136/bmjgh-2022-008833

16. Organización Mundial de la Salud. Agenda de Inmunización 2030. Una estrategia mundial para no dejar a nadie atrás [Internet]. 2020 [cited 2026 Nov 6]. Available from: Agenda de Inmunización 2030. Una estrategia mundial para no dejar a nadie atrás

17. González C. Programa nacional de inmunización en Chile, pasado, presente y futuro. Revista Médica Clínica Las Condes. 2020 May;31(3):225–32. doi:10.1016/j.rmclc.2020.04.005

18. Ministerio de Salud. Ministerio de Salud [Internet]. 2026 [cited 2026 Nov 6]. Vacunas del Programa Nacional de Inmunizaciones del Minsal. Available from: https://www.chileatiende.gob.cl/fichas/105622-vacunas-del-programa-nacional-de-inmunizaciones-del-minsal

19. Ministerio de Salud. Código Sanitario. Decreto Fuerza de Ley 725. Biblioteca del Congreso Nacional de Chile [Internet]. Chile; 2025. Available from: https://www.bcn.cl/leychile/navegar?idNorma=5595

20. Ministerio de Salud. Calendarios de Vacunación. Programa Nacional de Inmunizaciones [Internet]. Santiago, Chile: Ministerio de Salud; 2023 [cited 2023 Oct 10]. Available from: https://saludresponde.minsal.cl/calendarios-de-vacunacion/

21. Ministerio de Salud. Decreto 68 Exento Que Dispone Vacunación Obligatoria contra Enfermedades Inmunoprevenibles de la Población del País. Biblioteca del Congreso Nacional de Chile [Internet]. 2022. Available from: https://www.bcn.cl/leychile/navegar?i=1171309&f=2022-01-14

22. Departamento de Inmunizaciones. Guía Técnica-Práctica para el correcto Registro de Inmunizaciones. Ministerio de Salud [Internet]. 2025 [cited 2026 Nov 14]. Available from: https://vacunas.minsal.cl/wp-content/uploads/2025/09/Guia-tecnicapractica-para-el-correcto-registro-de-inmunizaciones-2025.pdf

23. Derqui N, Blake IM, Gray EJ, Cooper L V, Grassly NC, Pons-Salort M, et al. Timeliness of 24 childhood immunisations and evolution of vaccination delay: Analysis of data from 54 low- and middle-income countries. PLOS global public health. 2024;4(11):e0003749. doi:10.1371/journal.pgph.0003749 PubMed PMID: 39591390.

24. Lin LY, Lin CJ, Kuan CI, Chiou HY. Potential Determinants Contributing to COVID-19 Vaccine Acceptance and Hesitancy in Taiwan: Rapid Qualitative Mixed Methods Study. JMIR Form Res. 2023 Sep 12;7:e41364. doi:10.2196/41364 PubMed PMID: 37698904.

25. Subsecretaría de Salud Pública, Subsecretaria de Redes Asistenciales, División de Políticas saludables y Promoción, División de Planificación Sanitaria, División de Atención Primaria. Orientaciones Técnicas. Pertenencia Cultural en los Sistema de Información en Salud. Ministerio de Salud [Internet]. Santiago, Chile; 2018 [cited 2026 Nov 6]. Available from: https://repositoriodeis.minsal.cl/Publicaciones/2018/Noticias/2018.08.28_OT%20PERTINENCIA%20CULTURAL_web.pdf

26. Acevedo De La Harpe C, Jaramillo-Brun N. Calidad de datos en el Sistemas de Salud en Chile: Una deuda pendiente con la población indígena y migrante en Chile. Rev Med Chil. 2024 Nov;152(11):1130–7. doi:10.4067/s0034-98872024001101130

27. Departamento de Inmunizaciones, Subdepartamento de Farmacovigilancia. Guía de Vacunación Segura. Ministerio de Salud [Internet]. Santiago, Chile; 2013 [cited 2026 Nov 14]. Available from: https://www.ispch.cl/sites/default/files/Guia_de_Vacunacion%20_Segura_2013_0.pdf

28. Ministerio de Planificación y Cooperación. Ley 19253 Establece Normas sobre Protección, Fomento y Desarrollo de los Indígenas, y crea la Corporación Nacional de Desarrollo Indígena. Biblioteca del Congreso Nacional [Internet]. Chile: Diario Oficial; 1993 Oct 5. Available from: https://www.bcn.cl/leychile/navegar?idNorma=30620

29. Wei LJ, Lin DY, Weissfeld L. Regression Analysis of Multivariate Incomplete Failure Time Data by Modeling Marginal Distributions. J Am Stat Assoc. 1989 Dec;84(408):1065–73. doi:10.1080/01621459.1989.10478873

30. Collett D. Multiple events and event history modelling. In: Modelling Survival Data in Medical Research. Boca Raton: Chapman and Hall/CRC; 2023. p. 373–94. doi:10.1201/9781003282525-13

31. Lassi ZS, Naseem R, Salam RA, Siddiqui F, Das JK. The Impact of the COVID-19 Pandemic on Immunization Campaigns and Programs: A Systematic Review. Int J Environ Res Public Health. 2021 Jan 22;18(3):988. doi:10.3390/ijerph18030988

32. Ministerio del Trabajo y Previsión Social. Ley 20545 Modifica las Normas sobre Protección a la Maternidad e Incorpora el Permiso Postnatal Parental. Biblioteca del Congreso Nacional [Internet]. 2011 Oct 6. Available from: https://www.bcn.cl/leychile/navegar?idNorma=1030936

33. Programa Nacional de Salud de la Infancia, Chile Crece Contigo, UNICEF. Supervisión de Salud Integral Infantil. In: Norma Técnica para la Supervisión de Salud Integral de Niños y Niñas de 0 a 9 años en la Atención Primaria de Salud - Actualización 2021 [Internet]. Santiago, Chile: Ministerio de Salud; 2021 [cited 2026 Nov 14]. Available from: https://www.minsal.cl/wp-content/uploads/2021/12/Capitulo-3.pdf

34. Ministerio de Salud. Calendario de Vacunación 2019. Ministerio de Salud [Internet]. 2019 [cited 2026 Nov 14]. Available from: https://vacunas.minsal.cl/wp-content/uploads/2024/08/CALENDARIO-VACUNACION-2019.pdf

35. Obach A, Cabieses B, Alice Blukacz A, Sadler M, Bowen S, Carreño A, et al. Develando barreras y facilitadores para la vacunación post pandemia de COVID-19 en Chile: Oportunidades para reducir brechas y desigualdades en la cobertura desde una perspectiva de determinantes sociales de la salud. Reporte abreviado estudio [Internet]. Universidad del Desarrollo. Centro de Salud Global Intercultural.Instituto de Ciencias e Innovación en Medicina (ICIM), Facultad de Medicina Clínica Alemana. Facultad de Psicología; 2024. Available from: https://hdl.handle.net/11447/9215

36. Ministerio de Salud. Lineamiento Pueblos Indígenas - Programación en Red 2024. Ministerio de Salud [Internet]. 2024 [cited 2026 Nov 14]. Available from: https://www.minsal.cl/wp-content/uploads/2021/09/RPE-1-Lineamientos-de-pueblos-indigenas.pdf

37. Ministerio de Desarrollo Social y Familia. Situación de Pobreza [Internet]. Santiago, Chile; 2017 [cited 2026 Nov 14]. Available from: https://observatorio.ministeriodesarrollosocial.gob.cl/storage/docs/casen/2017/Resultados_pobreza_Casen_2017.pdf

38. Ministerio de Desarrollo Social y Familia. Ministerio de Desarrollo Social y Familia [Internet]. 2017 [cited 2026 Nov 14]. Encuesta de Caracterización Socioeconómica Nacional 2022. Available from: https://observatorio.ministeriodesarrollosocial.gob.cl/encuesta-casen-2017

39. Ministerio de Desarrollo Social y Familia. Acceso a Salud en la Población Chilena. 2024 Jun.

40. Fondo Nacional de Salud. FONASA [Internet]. 2026 [cited 2026 Nov 20]. Datos Abiertos. Available from: https://datosabiertos.fonasa.cl/dimensiones-beneficiarios/

41. Instituto Nacional de Estadísticas. Instituto Nacional de Estadísticas [Internet]. 2024 [cited 2026 Nov 14]. Censo 2024. Available from: https://censo2024.ine.gob.cl/resultados/

42. Pan American Health Organization. CE164/22 - Strategy and Plan of Action on Ethnicity and Health 2019-2025. Pan American Health Organization [Internet]. Washington, D.C, USA; 2019 [cited 2026 Nov 14]. Available from: https://iris.paho.org/items/f27f15fb-6818-4a2d-862b-ef54bbb527ad

43. Causey K, Fullman N, Sorensen RJD, Galles NC, Zheng P, Aravkin A, et al. Estimating global and regional disruptions to routine childhood vaccine coverage during the COVID-19 pandemic in 2020: a modelling study. The Lancet. 2021 Aug;398(10299):522–34. doi:10.1016/S0140-6736(21)01337-4

44. Shet A, Carr K, Danovaro-Holliday MC, Sodha S V, Prosperi C, Wunderlich J, et al. Impact of the SARS-CoV-2 pandemic on routine immunisation services: evidence of disruption and recovery from 170 countries and territories. Lancet Glob Health. 2022 Feb;10(2):e186–94. doi:10.1016/S2214-109X(21)00512-X

45. Sun X, Huang Z, Wagner AL, Prosser LA, Xu E, Ren J, et al. The role of severity perceptions and beliefs in natural infections in Shanghai parents’ vaccine decision-making: a qualitative study. BMC Public Health. 2018;18(1):813. doi:10.1186/s12889-018-5734-9

46. Ministerio de Salud. Calendario del Programa Nacional de Inmunizaciones 2026. Ministerio de Salud [Internet]. 2026 [cited 2026 Nov 14]. Available from: https://saludresponde.minsal.cl/wp-content/uploads/2025/08/CALENDARIO-INMUNIZACIONES-2026.pdf

47. World Health Organization. World Health Organization [Internet]. 2020 [cited 2026 Nov 14]. Hepatitis: Preventing mother-to-child transmission of the hepatitis B virus. Available from: https://www.who.int/news-room/questions-and-answers/item/hepatitis-preventing-mother-to-child-transmission-of-the-hepatitis-b-virus

48. Departamento de Inmunizaciones. Informe Preliminar de Cobertura Nacional de Inmunizaciones Año 2021. Ministerio de Salud [Internet]. Santiago, Chile; 2021 [cited 2026 Nov 14]. Available from: https://vacunas.minsal.cl/wp-content/uploads/2024/07/Informe-de-Coberturas_2021_enero_diciembre.pdf

49. Programa Nacional de Control y Eliminación de la Tuberculosis. Informe de Situación Epidemiológica y Operacional del Programa de Control y Eliminación de la Tuberculosis 2024. Ministerio de Salud [Internet]. 2024 [cited 2026 Nov 22]. Available from: https://diprece.minsal.cl/wp-content/uploads/2026/01/2026.01.20_INFORME-TUBERCULOSIS-2024.pdf

50. Instituto Nacional de Estadísticas, Servicio Nacional de Migraciones. Informe de Resultados de la Estimación de Personas Extranjeras [Internet]. Santiago, Chile: Servicio Nacional de Migraciones; 2024 [cited 2026 Nov 20]. Available from: https://serviciomigraciones.cl/estudios-migratorios/estimaciones-de-extranjeros/

51. World Health Organization. Ensuring the Integration of Refugees and Migrants in Immunization Policies, Planning and Service Delivery Globally: Global Evidence Review on Health and Migration (GEHM) Series. World Health Organization; 2022.

